# A combined genomics and lipidomics approach identifies SMS1-deficiency as a novel inherited metabolic disorder

**DOI:** 10.64898/2026.12.04.26368726

**Authors:** Johannes Kopp, Hristiana Lyubenova, Timo Sachsenheimer, Helena Milionis, Oliver Küchler, Leonard A. Koch, Viktor Glaser, Yaolin Pu, Victor D. Nowakowski, Dimitrios L. Wagner, Sajid Malik, Azmatullah Khan, Weizshen Ji, Saquib Ali Lakhani, Jana Marie Schwarz, Lena Luise Becker, Maria Grigoryev, Manuel Holtgrewe, Michaela Schweizer, Stefan Mundlos, Denise Horn, Björn Fischer-Zirnsak, Martina Zandl-Lang, Britta Brügger, Felix Boschann

## Abstract

**Purpose:** SGMS1 encodes sphingomyelin synthase 1 (SMS1), which catalyzes the reaction from ceramide to sphingomyelin. We aimed to investigate whether SMS1 deficiency causes a monogenic metabolic disorder.

**Methods:** Exome sequencing was performed in two unrelated families. Lipidomic profiles were analysed in different patient-derived tissues. Using CRISPR-Cas9 and base editing, different mutant HeLa cell-lines were generated. In patient-derived fibroblasts immunofluorescence and rescue studies by lentiviral gene transfer with the wildtype *SGMS1* were conducted.

**Results:** We identified biallelic *SGMS1* missense variants in three individuals from two unrelated families. One of the variants was found in a homozygous state in a third family from the literature. Affected individuals showed a non-progressive neurodevelopmental phenotype. Lipidomic analysis revealed reduced sphingomyelin levels in different patient-derived tissues. Measuring sphingolipids in HeLa mutant cell lines confirmed SMS1 deficiency. Abnormal morphology of the Golgi apparatus was detected in fibroblasts and HeLa mutant cell lines. Lentiviral gene transfer with the reference human *SGMS1* demonstrated a corrective effect on sphingomyelin levels and Golgi morphology.

**Conclusion:** As our data confirm SMS1 enzyme deficiency, we propose *SGMS1* as a novel disease gene and show the benefit of combined genomic and lipidomic analysis in the diagnosis of this ultra-rare monogenic disorder.

## Introduction

Sphingolipids (SL) are a complex group of lipids present in each mammalian cell type. Defects in sphingolipid metabolism due to deficient enzymes or transporter proteins often affect the skin or nervous system in particular^1,2^. The underlying pathological mechanisms include SL accumulation, impaired lysosomal degradation and disruption to various cellular processes, since many SLs act as bioactive molecules^3,4^.

SLs share a common sphingoid base backbone, which is formed in the endoplasmic reticulum (ER) through a *de novo* synthesis pathway by preferably condensating L-serine and palmitoyl CoA^4^. Further N-acylation with a fatty acyl-CoA yields dihydroceramide. Desaturation of this compound produces ceramide (Cer), the central precursor of more complex sphingolipids, such as phosphosphingolipids and glycosphingolipids^5,6^. The most prevalent phosphosphingolipid sphingomyelin (SM) is newly synthesized in the lumen of the Golgi network by the transfer of phosphocholine from phosphatidylcholine onto ceramide. This reversible enzymatic reaction is catalyzed primarily by sphingomyelin synthase 1 (SMS1, SMase1, EC 2.7.8.27)^7,8^. SMS1 is a 413 amino acid large protein, encoded by *SGMS1* (HGNC:29799, NM_147156.4) and comprises an N-terminal SAM domain and six helical transmembrane domains^7,9^. Two homologous proteins, sphingomyelin synthase 2 (SMS2) and SMS-related protein (SMSr), have been identified that share four conserved sequence motifs, known as D1-D4. While the sequence motifs D1 and D2 presumably only occur in SMS proteins, the motifs D3 and D4 form the catalytic triad and have a similar structure in the lipid phosphate phosphatase (LPP) family^7^. SMS2 is mainly located at the plasma membrane and, in addition to the synthesis of SM, also catalyzes the formation of the SM analog ceramide phosphoethanolamine (CPE)^10^. The less active SMSr, encoded by *SAMD8,* catalyzes the latter reaction in the ER lumen, thereby regulating ceramide levels^11^.

SM is one of the most abundant SLs. It facilitates biophysical properties such as rigidity and integrity of the plasma membrane and is involved in a variety of intracellular processes^12^. These include the regulation of cholesterol homeostasis in the plasma membrane, formation of lipid rafts and other microdomains for lipid signaling^5,13^. SM is degraded to ceramide at the plasma membrane, the Golgi apparatus, mitochondria and lysosomes by five different sphingomyelinases. The deficiency of the acid sphingomyelinase causes the lysosomal storage disorders Niemann-Pick syndrome A and B (MIM: 257200, 607616), with toxic intracellular accumulation of sphingomyelin.

However, an inherited SM synthesis defect by human SMS1 deficiency has not previously been described. Here we report three missense variants in *SGMS1* identified in biallelic state in three individuals from two unrelated families as the cause of a novel metabolic disorder mediated by reduced SM levels.

## Material and Methods

The study was performed in accordance with the Declaration of Helsinki and approved by the Ethics Committee of Charité – Universitätsmedizin Berlin (approval #EA2/177/18). The other affected individuals from family 2 were identified via GeneMatcher^14^. The parents gave their written consent for genetic testing and data publication. Literature research revealed two siblings from one additional family^15^.

### Exome sequencing

Peripheral blood samples from individual 1 and her unaffected parents were obtained for trio exome sequencing (ES) on an Illumina NovaSeq6000 sequencer (paired-end 2x 150 bp protocol) as part of a routine testing strategy. Sequence data were aligned and mapped to the human genome reference build GRCh37/hg19. Variants were called and filtered by minor allele frequency, mode of inheritance and predicted functional impact using the VarFish platform^16^.

The genomic DNA samples from family 2 were provided to Yale under its IRB-approved protocol with waiver of consent. ES on the two affected individuals (individuals 2 and 3) and an unaffected brother was conducted at the Yale Center for Genomic Analysis (YCGA) through the Yale Pediatric Genomics Discovery Program (PGDP) as previously described ^17^. Capture was performed on xGen Exome v2 from IDT followed by Illumina DNA sequencing (NovaSeq 6000) using YCGA WES protocol. Paired-end sequence reads (2x101 bases) were aligned and mapped to the human genome reference build GRCh37/hg19. The custom pipelines from YCGA including GATK, ANNOVAR, gnomAD population allele frequencies, OMIM and ClinVar citations, and numerous in-silico attributes were used for variant calling and annotation. The exonic or splice-site rare variants that exhibited high quality sequence reads were filtered by minor allele frequency, mode of inheritance and predicted functional impact.

### Lipid analysis of plasma, cerebrospinal fluid, and patient fibroblasts

Quantitative mass spectrometric lipid analysis was performed on EDTA-blood plasma, cerebrospinal fluid (CSF), fibroblast samples from patient 1, control groups and HeLa cell lines. Details are provided in supplemental methods. All information is reported in the Lipidomics Minimal Reporting Checklist ^18^ and MS data are available via Metabolights.

### Cell culture

Dermal fibroblasts from the affected individual 1 and unaffected controls as well as HeLa cells were cultivated in DMEM (4.5 g/l Glucose, Gibco) with 10% fetal calf serum (Gibco), 1% GlutaMAX (Gibco) and 1% Penicillin/Streptomycin (Gibco) at 37°C and 5% CO2.

### RNA extraction and cDNA synthesis

Cells were lysed in Trizol (Thermo Fisher Scientific) and total RNA was extracted using the Direct-Zol RNA Miniprep kit (Zymo Research). cDNA was transcribed using the RevertAid H Minus First Strand cDNA Synthesis Kit (Thermo Fisher Scientific).

### Quantitative RT-PCR

Quantitative PCR was carried out using Eva Green (Solis BioDyne) on a QuantStudio 03 system (Thermo Fisher Scientific) using a pair of primers located in exon 7-8. All primer sequences are listed in supplemental table S2.

### Cell model generation

For CRISPR-Cas9 gene editing, HeLa cells were transfected with precomplexed Cas9 ribonucleoproteins (RNP) and single-stranded Alt-R™ HDR Donor Oligo (IDT) (sgRNA/DNA sequences; supplemental table S2). The 100 bp DNA oligos served as HDR templates for the introduction of the G284S and T286M variant and consisted of homologous regions flanking the cleavage position. To generate the R226Q and Q127* variants, the base editors CBE4max-SpG-P2A-EGFP (Addgene #139998) and BE4_RrA3F (Addgene #138340) were cloned into a plasmid containing a dT7 promoter, Kozak sequence, 5′ and 3′ UTRs (Trilink). More details in supplemental methods.

### Immunofluorescence

Primary dermal fibroblasts and HeLa cells were grown on glass coverslips overnight. Fixation was performed for 10 min in 4% paraformaldehyde at room temperature. The cells were permeabilized using 0.1% Saponin in 3% BSA in 1x PBS for 20 min at room temperature. Immunofluorescence staining was performed for TGN46 (rabbit anti-TGN46; PA5-23068, Thermofisher, 1:500), GM130 (mouse anti-GM130; 610823, BD Biosciences, 1:500), EEA1 (mouse anti-EEA1; #610457, BD Biosciences, 1:1000) and SMS1 (rabbit anti-SMS1; 19050-1-AP, Proteintech, 1:500) overnight in 3% BSA in 1x PBS. For staining of LC3 (rabbit anti-LC3; #2775S, Cell Signaling Technology) cells were fixed using ice-cold 100% Methanol for 10min at 4°C without extra permeabilization. Secondary antibody stainings were performed using anti-mouse IgG Alexa Fluor 488 (A21202, Invitrogen, 1:500) and anti-rabbit IgG Alexa Fluor 555 (A21572, Invitrogen, 1:500). Pictures were taken using a LSM700 (Zeiss) confocal microscope or an Axioscope 5 (Zeiss) and analyzed by Zen 3.4 software. Each experiment was performed three times.

### Immunoblot

Total protein lysates of HeLa cells were extracted in RIPA buffer (150 mM NaCl, 50 mM Tris, 5 mM EDTA, 1% Triton X-100, 0.25% Des-oxycholate, 5% SDS) containing protease inhibitor (cOm-plete, Roche). 20 μg of protein per lane was separated by SDS-PAGE, transferred to nitrocellulose membrane and probed with primary antibodies. Immu-noblot staining was performed for SMS1 (rabbit anti-SMS1; 19050-1-AP, 1:1.000, Proteintech) and GAPDH (anti-GAPDH, #AM4300, 1:20.000 ThermoFisher). Membranes were incubated with IRDye-/ HRP-conjugated secondary anti-bodies (926-32211/800CW goat anti-rabbit, 1:10.000 and 926-68072/680RD donkey anti-mouse, 1:20.000, LICOR Biosciences). Signals were detected with OdysseyFc Imaging System and Image Studio software (LI-COR Biosciences).

### SMS1 variant overexpression in HeLa cells

To investigate the intracellular localization of the SMS1 variants, we amplified the *SGMS1* open reading frame (ORF) from cDNA derived from an unaffected control and subcloned it into a plasmid vector driven by CMV promoter and containing a Kozak consensus sequence. The construct was tagged by a C-terminal Myc-DDK-Tag. The variants c.677G>A p.Arg226Gln (SGMS1-p.R226Q), c.850G>A p.Gly284Ser (SGMS1-p.G284S) and c.857C>T p.Thr286Met (SGMS1-p.T286M) were introduced by site-directed mutagenesis using PCR polymerase Kapa Hotstart HiFi (Roche) and In-Fusion cloning kit (Clontech, Takara). Oligo sequences are listed in supplemental table S2.

The previously generated HeLa *SGMS1* knockout cells (SGMS1-p.Q127*) were seeded with a density of 200.000 cells per 6-well on coverslips and transfected with 1.5 µg of the generated plasmids using Lipofectamine 3000 (Thermo Fisher Scientific) according to the manufacturer’s instructions. 48 hours post transfection cells were fixed and stained as mentioned above.

### Electron microscopy

Primary dermal fibroblasts were fixed with 1% wt/vol glutaraldehyde and 4% wt/vol paraformaldehyde in PBS overnight. Thereafter they were harvested and spun down at 1,000 x g for 10 min in a 1.5 mL microcentrifuge tube. The cells were spun down 3 times after each washing step with 0.1 M cacodylate buffer and embedded in low melting agarose. The solidified agarose containing pellet was cut on ice into small pieces of about 1 – 2 mm. After 3 more washing steps with cacodylate buffer they were osmicated using 1% osmium tetroxide in cacodylate buffer. Following osmication, the sections were dehydrated using ascending ethyl alcohol concentration steps, followed by two rinses in propylene oxide. Infiltration of the embedding medium was performed by immersing the samples in a 1:1 mixture of propylene oxide and Epon and finally in neat Epon and polymerized at 60 °C. Semithin sections (0.5 µm) were prepared for light microscopy and mounted on glass slides after staining with 1% Toluidine blue. Ultrathin sections (60 nm) were examined in an EM902 (Zeiss, Germany). Pictures were taken with a TRS 2K digital camera (A. Tröndle, Moorenweis, Germany).

### Lentiviral gene transfer

For lentiviral overexpression of SMS1, the human *SGMS1* ORF (NM_147156) was tagged with a MYC-DDK flag and cloned into the lentiviral shuttle vector FUGW^19^. This lentiviral shuttle vector under the control of a CAG promoter contains a GFP-sequence and a puromycin-resistance cassette. Lentiviruses were produced in HEK293 cells by the Viral Core Facility of the Charité – Universitätsmedizin Berlin.

Dermal fibroblasts from patient 1 and an unaffected control were transduced using lentivirus “*Empty/GFP*” or “*SGMS1-WT*” at MOI 10 in the presence of 8 µg/mL polybrene (Bio-Techne)^19,20^. Five days post transduction cells were selected using 1.5 µg/mL puromycin (Merck) for 48 h.

### Statistical analysis

Statistical analyses were performed in Prism v8.3 (GraphPad) using two-way analysis of variance (ANOVA) or Student’s t-test. Figures were designed with BioRender.

## Results

### Case reports

Due to privacy concerns information about clinical data (case reports and clinical table) has been largely removed in this preprint and can be shared upon request to the corresponding author.

#### Family 1

The index patient (individual 1) had global developmental delay. Electroencephalography (EEG) and electrophysiological examinations were unremarkable. A cranial MRI (cMRI) scan showed dysmyelination, subependymal heterotopias and hypoplastic supratentorial parenchyma (Figure 1A). A comprehensive metabolic examination and an abdominal sonography were unremarkable. The cerebrospinal fluid (CSF) examination revealed an increased opening pressure, prompting the treatment with acetazolamide. Further testing detected a sensorineural hearing loss, and a hearing aid was fitted in early childhood. IQ testing (Snijders-Oomen Non-verbal; SON-R 2-8) revealed a score of 54. She had problems with concentration, impulse control and sleep. Two further cMRI examinations confirmed the previous findings: white matter gliosis, subependymal signal alterations and constant hypoplastic supratentorial parenchyma. Overall, her psychomotor development is slowly improving, and no signs of neurologic regression were noted. Genetic diagnostics using karyotyping and chromosomal microarray analysis revealed no abnormalities, and thus, trio exome sequencing was initiated.

**Figure 1.**
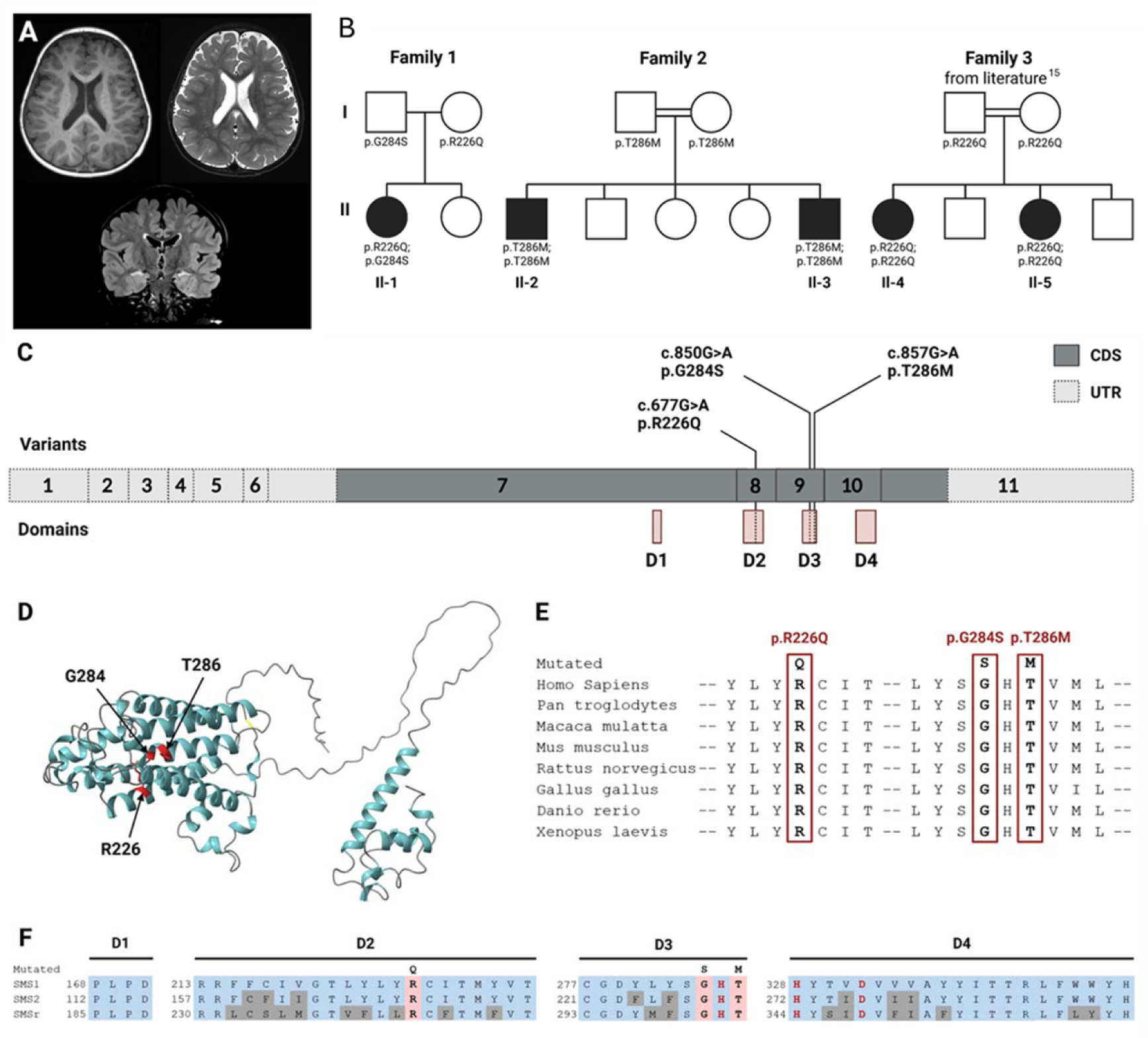
Genetic characterization of the affected individuals. **A**. Axial and coronal cMRI images of individual 1. The upper left shows an axial T1-MPRAGE image demonstrating progressive subcortical parenchymal volume loss with widening of inner and outer CSF spaces. The upper right displays an axial T2 TSE fat-saturated image with markedly enlarged supratentorial CSF spaces. The lower coronal T2-FLAIR image depicts diffusely distributed, age-atypical T2-hyperintense gliotic changes in the bilateral subcortical frontal white matter. **B**. Pedigrees of five affected individuals (II-1-5) from three unrelated families. Pathogenic variants at protein level of SMS1 are indicated for the parents and the affected individuals of each family. **C**. Schematic representation of *SGMS1* exons with the position of the identified pathogenic variants. The highly conserved protein domains (D1-4) are annotated and presented in pink. Coding sequence, CDS; Untranslated region, UTR. **D**. Alphafold^24^ & ChimeraX^25^ 3D model of SMS1 protein showing the variants position. **E**. Multiple sequence alignment of SMS1 protein across different species showing the high conservation at the position of the detected missense variants. Protein alignments were generated using Clustal Omega^26^. **F**. Sequence alignment of the four conserved homology motifs D1-D4 across human SMS1, SMS2 and SMSr proteins. The affected residues are highlighted in bold and underlined in pink, while the catalytic triad (H285, H328 and D332) comprising the HDD motif is indicated in bold red.

#### Family 2

Two affected brothers (individuals 2 and 3) were identified. Individual 2 is an adult male who presented with moderate ID, speech apraxia and episodes of aggressive behavior. His motor development was normal, but speech was significantly delayed, with continuing difficulties in articulation. Although typically calm, he exhibited physical aggression. His last neurological examination revealed impairment of higher cortical and cognitive functions, including memory, abstract thinking, judgment, and cortical sensory discrimination, with associated dysarthria. Orientation, gait, and basic motor function were relatively preserved. His younger brother, individual 3, presented with severe ID, speech apraxia, hyperactivity and aggressive behavior with an OFC 52 cm and height of 141 cm. Despite normal growth parameters at birth, his motor and speech development have been markedly delayed and he remains largely non-verbal. His behavior is characterized by frequent aggression and hyperactivity, and he is not toilet trained. He experienced three episodes of seizures in infancy but currently shows no signs of epilepsy.

#### Family 3

Literature research identified two further siblings with moderate ID and a homozygous *SGMS1* missense variant (Figure 1B, Family 3) (SysNDD database ID:2387)^15,21^.

### Identification of *SGMS1*-variants

Trio ES in family 1 identified two rare, highly conserved missense variants in *SGMS1* in compound heterozygous state (Figure 1B and supplemental figure 1A). Segregation analysis by Sanger sequencing confirmed the absence of this combination in the unaffected sibling. The maternally inherited variant c.677G>A p.Arg226Gln is predicted to be deleterious by multiple tools: CADD v.1.7: 33, REVEL: 0.791, AlphaMissense: 0.998. It is listed once in heterozygous state in gnomAD v4.1.1. The variant is located within the third transmembrane domain of the SMS1 protein and affects a residue (bold) within the highly conserved sequence motif D2 [R R *X_8_* Y *X_2_* **R** *X_6_* T] (Figure 1C and 1D), which is shared between SMS1, SMS2 and SMSr^22^ (Figure 1F). This variant was also detected in a homozygous state in the two affected siblings from the literature report^15^. Segregation analysis confirmed that the two unaffected brothers from family 3 are not homozygous for this variant *(personal communication)* (Figure 1B).

The paternally inherited variant c.850G>A p.Gly284Ser is listed twice in heterozygous state in gnomAD v4.1.1 and is consistently predicted to be pathogenic by different tools: CADD: 32, REVEL: 0.779, AlphaMissense: 0.994. The variant is located in the fourth transmembrane domain within the D3-sequence motif [C G D *X_3_* S* **G** <u>H</u>* T] (Figure 1C) and affects the residue (bold) immediately adjacent to histidine, which is part of the enzymes catalytic triad H285, H328, D332 (HDD-motif). Interestingly, site-directed mutagenesis of the adjacent S283 and H285 in HeLa cells has been reported to result in SMS1 deficiency^23^.

Duo ES of individuals 2 and 3 identified the rare missense variant c.857G>A p.Thr286Met in a homozygous state in both affected brothers (Figure 1B, supplemental figure 1B and 1C). Sanger sequencing excluded homozygous appearance in the three unaffected siblings. This variant is listed twice in heterozygous state in gnomAD v4.1.1 and has pathogenic prediction scores: CADD: 33; REVEL: 0.615; AlphaMissense: 0.943. The variant affects the amino acid (bold) located directly C-terminal to the active site residue H285 within the above mentioned D3 motif [C G D *X_3_* S* G <u>H</u>* **T**] (Figure 1C and F). All three missense variants identified are localized at positions in the SMS1 protein that show a high level of conservation across different species (see Figure 1E).

### Functional consequences of *SGMS1* missense variants in individual 1

Since SMS1 catalyzes the conversion of ceramide (Cer) to sphingomyelin (SM), one of the most abundant components of the lipidome (Figure 2A), we performed untargeted lipid analysis on accessible clinical samples from individual 1. In the simplest case of SMS1 deficiency, a decrease in the product (SM) would be expected. Consistent with the predictions, we observed a reduction in SM levels in the plasma to 70% compared with a healthy control (Figure 2B). The unaffected sister of individual 1 as well as both heterozygous parents did not show a reduction in SM levels. In addition, we found a reduction to 37% of normal SM levels in CSF of individual 1, when compared to an unaffected, age- and sex-matched control cohort (Figure 2C).

**Figure 2.**
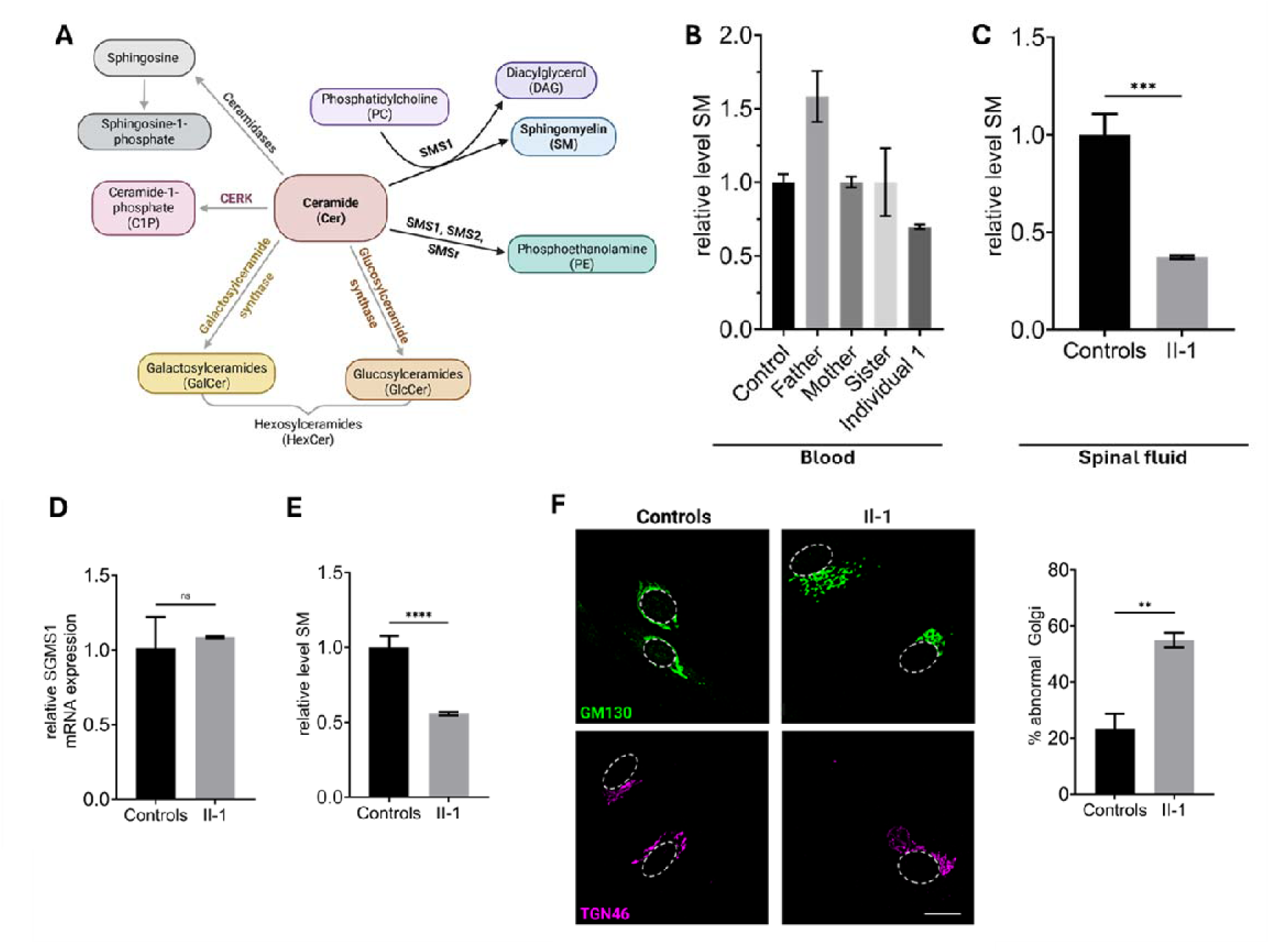
Characterization of fibroblasts from individual 1 (Il-1). **A**. Schematic illustration of the sphingolipid pathway and ceramide as the central component. Sphingomyelin synthase (SMS1) catalyzes the transfer of the phosphocholine headgroup from phosphatidylcholine (PC) to ceramide (Cer) in the Golgi apparatus, generating sphingomyelin (SM) and diacylglycerol (DAG) as a by-product. Alternative sphingolipid pathways include the synthesis of hexosylceramides, ceramide-1-phosphate, sphingosine-1-phosphate and phosphoethanolamine.^1^ **B**. Untargeted lipidomic analysis of SM on EDTA-plasma of the heterozygous father and mother, an unaffected sister, one healthy control and individual 1 in n=3 technical replicates. **C.** Untargeted lipidomic analysis of SM on spinal fluid of individual 1 and sex-matched control cohort of n=4 controls. Students t-test: P***<0.001. **D**. Quantitative RT-PCR of *SGMS1* mRNA levels on patient-derived fibroblasts of individual 1 and three unaffected controls. Students t-test: ns: not significant. **E**. Untargeted lipidomic analysis of SM on dermal fibroblasts from individual 1 (II-1) relative to three unaffected control cell lines. Students t-test: P****<0.0001. **F**. Left: Representative images of immunofluorescence staining of the *cis*-Golgi (GM130, green) and *trans*-Golgi (TGN46, pink) in control and Il-1-derived fibroblasts showing abnormal Golgi morphology with enlarged Golgi stacks. Nuclei are labeled with a dotted line. Scale bar: 20 μm. Right: Quantification of abnormal Golgi morphology of dermal fibroblasts from individual 1 and three unaffected control lines. n=3 of biological/technical replicates (n=3 controls), n=3 independent repetitions of the experiment, at least 100 cells were analyzed for each cell line and experiment. Students t-test: P**<0.01.

To further characterize the effect of these variants at the cellular level, primary dermal fibroblasts were cultured from individual 1. These cells (referred to as II-1) were subsequently used for further analysis, with RT-PCR revealing no differences in *SGMS1* expression compared to unaffected controls (Figure 2D). Consistent with the measurements from plasma and CSF, lipidomics analysis revealed a reduction of SM levels in whole cell lysates of the primary dermal fibroblasts to approximately 38% compared to unaffected controls (Figure 2E).

SMS1 is located in the Golgi apparatus and plays a crucial role in membrane composition. Previous studies have demonstrated the tubulation of Golgi stacks in HeLa cells treated with the SMS inhibitor D609^27^. To investigate whether inherited SMS1 deficiency is associated with similar structural patterns, immunofluorescence stainings of the cis- and trans-Golgi were conducted. These experiments showed abnormal Golgi morphology with extensive tubulation in about 55% of cells from individual 1, compared to approximately 23% of cells from unaffected controls, representing a 2.4-fold increase in cells exhibiting abnormal Golgi morphology (Figure 2F).

Since many sphingolipidoses result in accumulation of toxic metabolites, we aimed to investigate whether classical hallmarks of lipid storage disorders, such as lipid droplets or defective autophagosomes are present in patients’ cells. Electron microscopy revealed an aggregation of lipid droplets and vacuoles in fibroblasts from individual 1 compared to unaffected controls (supplemental figure 2A). However, immunofluorescence staining of early endosomes and autophagosomes did not reveal any significant alterations (supplemental figure 2B).

### Lentiviral overexpression of *SGMS1*-WT rescues cellular phenotype

To verify that reduced SM levels and abnormal Golgi structure are a consequence of biallelic *SGMS1* variants, we performed lentiviral-based gene transfer to complement the patient-derived fibroblasts of individual 1 with the reference human sequence of *SGMS1 (SGMS1-*WT) (Figure 3A). Successful gene transfer was confirmed by RT-PCR analysis which revealed a strong overexpression of *GFP* in the cells post lentiviral gene transfer compared to untreated controls (supplemental figure 3). Compared to cells transduced with the GFP empty vector “GFP” (carrying the *GFP* transgene alone), the SM level was normalized in cells expressing the *SGMS1*-WT transgene (Figure 3B). Furthermore, the relative number of cells showing abnormal Golgi structures was reduced after transduction with *SGMS1*-WT to a level comparable with control cells expressing the GFP empty vector (Figure 3C). These results suggest that the biochemical and morphological alterations observed in patient cells are due to a deficiency of normal SMS1 protein function.

**Figure 3.**
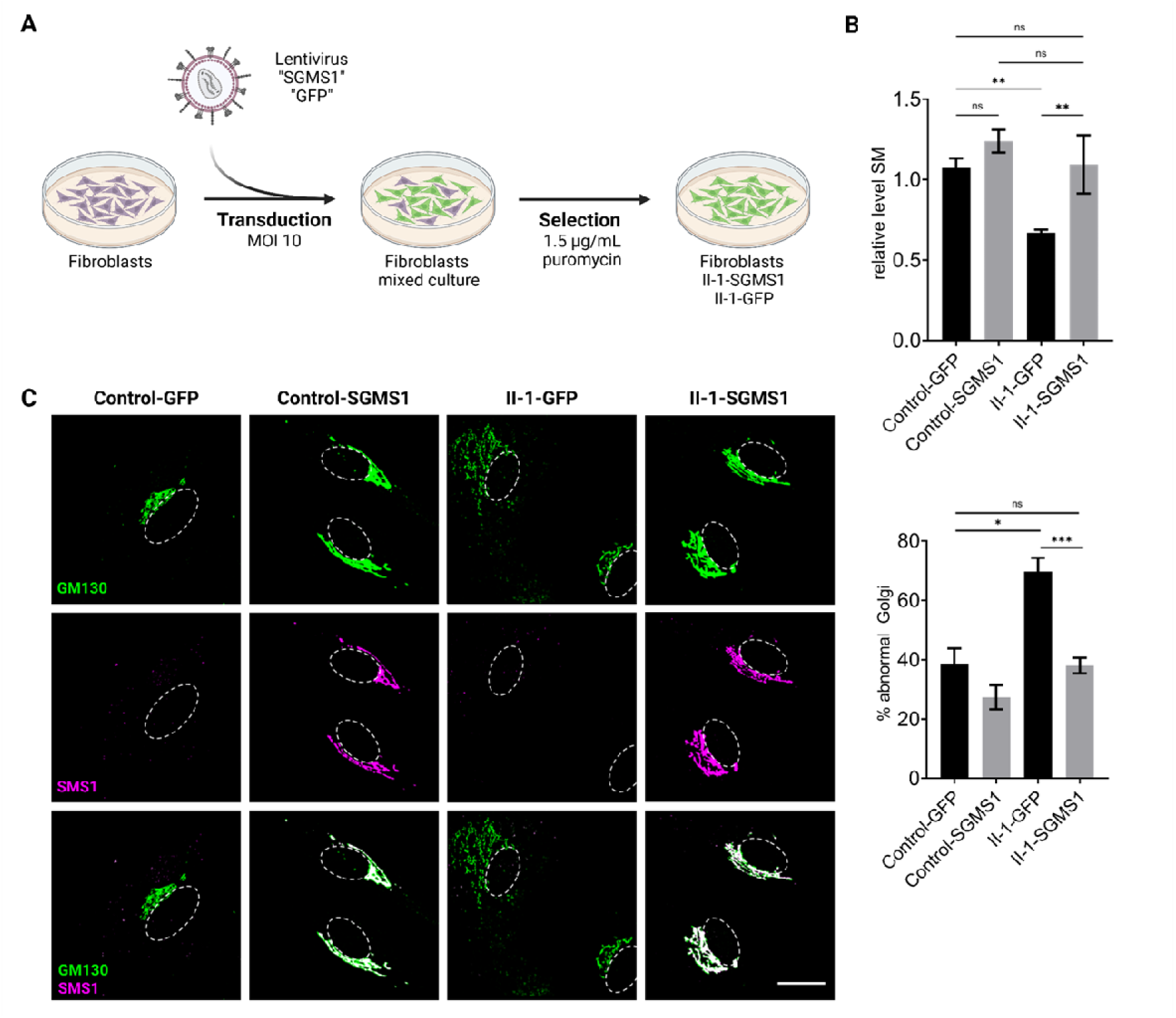
Lentiviral complementation of *SGMS1* in fibroblasts. **A**. Schematic illustration of lentiviral gene transfer strategy. Dermal fibroblasts from individual 1 and one unaffected control were treated with either control lentivirus carrying GFP transgene (“GFP”) or *SGMS1*-WT ORF/transgene (“SGMS1”). The transgenes integrate randomly into the genome of the treated cells and express either GFP or GFP and WT SMS1. After selection with puromycin only successful transduced cells survive. **B**. Untargeted lipidomic analysis was performed on fibroblasts post lentiviral gene transfer. SM levels normalized in II-1-SGMS1 cells, reaching a level comparable to that in Control-GFP cells. ANOVA: P**<0.01, ns: not significant. **C**. left: Representative images of immunofluorescence staining of *cis*-Golgi marker GM130 (green) and SMS1 (pink) post lentiviral gene transfer. Lentiviral overexpression of SMS1 restores the normal shape of the Golgi apparatus, comparable to that of Control-GFP cells. Nuclei are labeled with a dotted line. Scale bar: 20 μm. Right: Quantification of abnormal Golgi morphology post lentiviral gene transfer. n=3 independent repetitions of the experiment, at least 100 cells were analyzed for each cell line and experiment. Students t-test: P**<0.01, P***<0.001, ns: not significant.

**Figure 4.**
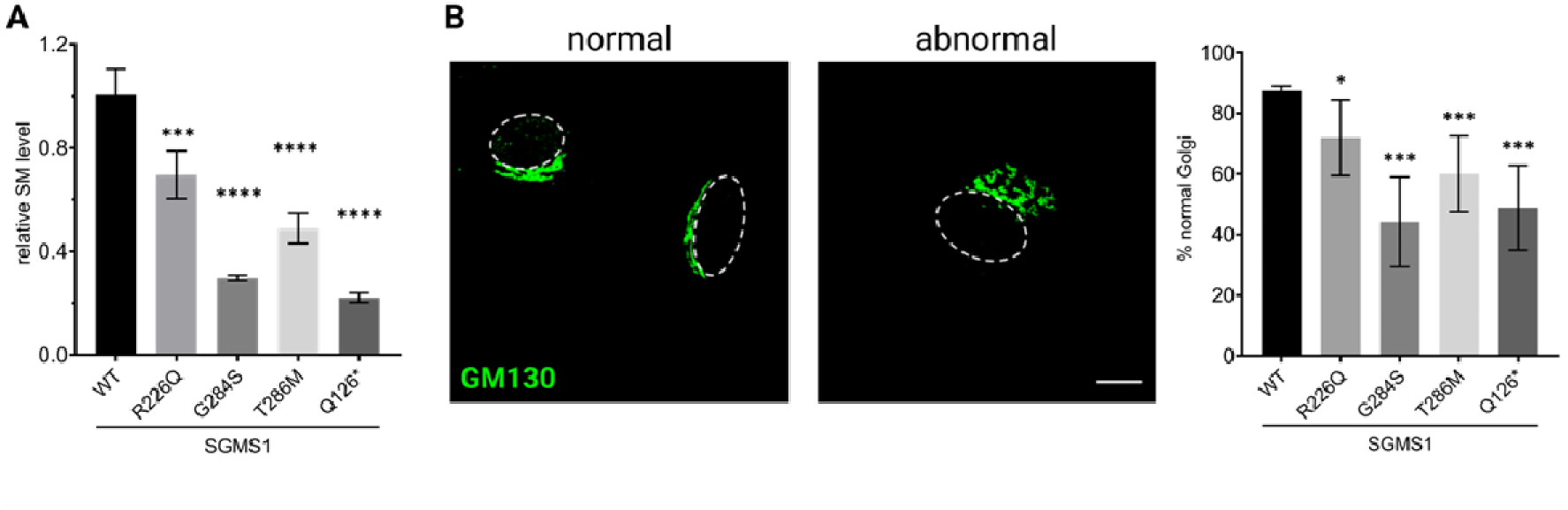
Genome edited *SGMS1*-HeLa cell models. **A**. Untargeted lipidomic analysis of SM was performed on mutant HeLa cell lines relative to HeLa WT control cells. ANOVA: P*<0.05, P**<0.01, P***<0.001, P***<0.0001. **B**. Left: Representative immunofluorescence staining of the *cis*-Golgi (GM130, green) in HeLa cells showing a characteristic normal and a dysmorphic (abnormal) Golgi with extensive tubulation. Nuclei are labeled with a dotted line. Scale bar: 10 μm. Right: Quantification of abnormal Golgi morphology in the mutant HeLa cell lines compared to HeLa WT cells. n=3 independent repetitions of the experiment, at least 100 cells were analyzed for each cell line and experiment. Asterisks indicate significance in comparison to WT. Students t-test: P*<0.05, P***<0.001.

### Genome-edited cell model mimics SMS1-deficient cellular phenotype

As no patient-derived cells were available from the other patients, we generated HeLa cells that carried the missense variants from family 2 and 3, i.e., p.(R226Q) and p.(T286M), in a homozygous state using base editing and CRISPR-Cas approaches. Furthermore, we generated a cell line homozygous for the p.G284S variant from family 1 and a fourth line homozygous for a premature stop codon p.Q127* to mimic a complete loss of SMS1 activity (see supplemental figure 4A). Immunoblot confirmed SMS1 deletion in the knockout cell line (see supplemental figure 4B). Overexpression of SMS1 variants in the *SGMS1* knockout cell line showed their localization in the Golgi apparatus (supplemental figure 4C). We subsequently conducted untargeted lipidomic analyses on the generated cell lines to validate the variants as being causative of SMS1 enzyme deficiency. Notably, SM levels were significantly reduced in all cell lines carrying homozygous *SGMS1* missense variants, ranging from 70% of normal (p.R226Q) to 30% of normal (p.G284S). The *SGMS1* knockout cell line p.Q127* exhibited the most significant reduction in SM, to approximately 22% relative to the WT cell line (Figure 3A). Immunofluorescence staining of the cis-Golgi revealed abnormal Golgi apparatus morphology in all mutant HeLa cell lines, at ratios ranging from 34% (p.R226Q) to 49% (p.G284S), compared to 16% in control cells (Figure 2B). These results closely resemble those observed in patient-derived fibroblasts, thus underlining that the described *SGMS1* missense variants are causative of the observed cellular phenotype.

After functional characterization, we classified the variants according to the ACMG/AMP^28^ and the ACGS 2024 guidelines^29^ as pathogenic: R226Q (PS3, PM1_sup, PM2, PM3, PP1_mod, PP3), G284S (PS3, PM1, PM2, PM3, PP3), T286M (PS3, PM1, PM2, PM3_sup, PP1_mod, PP3).

## Discussion

We identified biallelic variants in *SGMS1*, which encodes sphingomyelin synthase 1 (SMS1), in three individuals from two unrelated families, via exome sequencing. The clinical phenotype comprises a stable but variable GDD/ID phenotype without signs of developmental regression. The three different missense variants (R226Q, G284S, T286M) affect highly conserved amino acids in functional domains and two of the variants are located in proximity to residues of the catalytic triad. Furthermore, we found two affected sisters from a consanguineous family in the literature, who are homozygous for the detected variant R226Q^15^. Overall, individuals from families 2 and 3 tended to be more severely affected, especially regarding motor function in the siblings from family 3. However, a dual molecular diagnosis cannot be excluded in this family. Furthermore, because individual 1 was assessed at a young age, and detailed phenotyping (e.g., MRI scans or hearing tests) could not be performed in affected individuals from the other families, comprehensive delineation of the phenotypic spectrum remains limited.

Since SMS1 synthesizes sphingomyelin from ceramide and phosphocholine at the Golgi apparatus, an untargeted lipidomic analysis was conducted, demonstrating reduced plasma levels of sphingomyelin in patient-derived plasma, cerebrospinal fluid and fibroblasts. Reduced sphingomyelin levels were also observed in each mutant missense HeLa cell line. Our rescue studies showed normalization of SM levels with transduction of reference *SGMS1* into proband cells. Thus, multiple complementary studies provide supporting evidence that the aforementioned missense variants cause a clinical disorder characterized by SMS1 deficiency.

Our lipidomic data are consistent with the literature: In 2007, the activity of SMS1 and SMS2 was tested using an siRNA approach in HeLa cells. SMS1 was responsible for 60–80% of SM formation and reducing SMS1 enzyme activity to 10-20% led to a 20% reduction in total SM levels^10^. In a further study, *SGMS1* was knocked out in HCT116 cells using a CRISPR-Cas9-mediated gene trap cassette insertion, which led to a 34% reduction of SM levels^30^.

Overall, SM levels were constantly reduced in all measurements, whereas shifts in the abundance of other metabolites in alternative efflux pathways were not consistently detectable (see supplemental figure 5). The difficulties in capturing the broad sphingolipid metabolic processes are well known^31^. Notably, sphingolipid metabolism is a complex and dynamic process involving approximately 40 enzymes, with most reactions being closely interlinked and reversible^32^. Furthermore, these reactions not only occur in different cellular compartments, but SL metabolism also varies in different tissues at different stages of development.

As the patients in this report primarily exhibited non-progressive neurological symptoms, SMS1 deficiency may be better tolerated in non-neuronal tissues and at later stages of development. In line with this assumption, defects in other SL pathways, such as *de novo* ceramide synthesis, glycosphingolipid synthesis and non-lysosomal degradation, have been previously described as non-progressive disorders with heterogeneous clinical symptoms, such as leukodystrophy, peripheral neuropathy, epilepsy and movement disorders^3^. For example, biallelic loss-of-function variants in *DEGS1* (HGNC:13709) lead to a disorder involving leukoencephalopathy, hypomyelination, atrophy and peripheral neuropathy (MIM: 618404)^33^. The encoded enzyme dihydroceramide desaturase catalyzes the conversion of dihydroceramide to ceramide in the *de novo* biosynthesis pathway in the ER. Additionally, heterozygous missense variants in *CERT1* (HGNC: 2205), that encodes a transporter which controls the non-vesicular transport of ceramides from the ER to the trans-Golgi network (TGN) for conversion to sphingomyelin, were found in patients with ID, epilepsy, muscular hypotonia, reduced pain sensitivity and behavioral abnormalities (MIM: 616351)^34^. The detected variants resulted in CERT1 overactivity, leading to elevated dihydrosphingomyelin and sphingomyelin levels. Therefore, tightly regulated sphingomyelin levels appear to play a decisive role in neuronal development. Likewise, in Neuro-2a cells, SMS1 depletion via an RNA interference approach, resulted in impaired migration, neurite outgrowth, and cell cycle progression^35^.

However, it is unclear whether the phenotype results from SM deficiency alone, the accumulation of other sphingolipid subclasses, or disturbed intracellular processes. In the case of SM deficiency, an important structural component of various cell membranes, including neuronal cell membranes, would be affected. SM is also important for sequestering cholesterol, receptor function and forming microdomains, that serve as hubs for signaling cascades^36^. It is also conceivable that, in addition to pure sphingomyelin deficiency, the compensatory accumulation of other metabolites has a toxic effect. In this regard, the EM images of individual 1 derived fibroblasts revealed structures that resembled lipid droplets, which could represent the deposition of accumulated metabolites. The diverse processes for which SM homeostasis is relevant, such as autophagy^37^ and vesicle trafficking at the Golgi, have recently been comprehensively reviewed^5^. Although we could not detect any obvious changes in the appearance of the early endosome or autophagosomes, we did observe a significant alteration to the structure of the Golgi apparatus. In mutant HeLa cells, the degree of SM deficiency tended to correlate with the extent of Golgi structural alterations. These alterations resembled the tubular Golgi structure formed when SMS1 is inhibited, which highlights the importance of SMS1 in facilitating proper vesicle budding, probably by regulating DAG and PKD levels.

In summary, we describe a SM synthesis defect due to SMS1 deficiency as a novel inherited metabolic disorder, primarily manifesting with neurological symptoms. Studying further cases in the future will help to delineate the phenotypic spectrum and the exact molecular consequences of SMS1 deficiency. Due to the high abundance of SM in plasma, CSF, and fibroblasts, uncertain *SGMS1* variants (VUS) can be tested via a lipidome profile from clinical accessible tissues. This study highlights the effectiveness of combining DNA sequencing and MS-based lipidomics to interpret rare genetic variants related to sphingolipid metabolism. As the lentiviral rescue approach was successful, SMS1 deficiency may represent a candidate for future therapeutic approaches such as enzyme replacement therapy, RNA or gene therapy.

## Data availability

All the data required to evaluate the conclusions of the paper are presented in the main article and the supplemental data. Supplemental information is available as supplemental methods, supplemental figures S1-5 and tables S1 and S2.

The pathogenic variants have been uploaded to ClinVar (ID: VCV004533203.1, VCV004533204.1, VCV004533205.1). Information regarding lipidomic profiling is reported in the Lipidomics Minimal Reporting Checklist. MS data are available via Metabolights. Both data sets will be made publicly available upon publication.

Further requests for materials should be addressed to F.B. and J.K.

## Data Availability

All data produced in the present study are available upon reasonable request to the authors

## Acknowledgements

F.B. is a participant in the Clinician Scientist Program (CS4RARE) of the Alliance4Rare funded by the Eva Luise and Horst Köhler foundation and associated with the BIH Charité Clinician Scientist Program. The authors gratefully acknowledge the data storage service SDS@hd supported by the Ministry of Science, Research and the Arts Baden-Württemberg (MWK) and the DFG through grant INST 35/1803-1 FUGG and INST 35/1804-1 LAGG.

## Funding

The project was seed funded as part of the Einstein Kickbox project by the Einstein Center for Regenerative Therapies (ECRT). The RNA sequencing was carried out at the production site Cologne (Cologne Center for Genomics (CCG)). Work of B.B. is funded by the Deutsche Forschungsgemeinschaft (DFG, German Research Foundation) - Project Number 278001972 -TRR 186 (Z04) and by the Federal Ministry of Education and Research (BMBF) under grant number FKZ 01EJ2503B

## Author contribution

F.B. and J.K. designed the study. J.K., M.Z.L., B.B., H.L., T.S., H.M., L.K., V.K., Y.P., M.S. and V.N. performed experiments and were involved in data analysis. O.K. and O.S. contributed bioinformatics analysis. F.B., D.H., SA.M., A.K., J.M.S. and L.L.B. performed the clinical evaluation of the affected individual. F.B., L.J., W.J. and S.A.L analyzed NGS data. ST.M., D.H., B.F.Z., M.Z.L, B.B., M.S. and D.L.W. provided resources. H.L. and J.K. were involved in visualization. F.B. and J.K. wrote the original manuscript draft. All authors critically revised the manuscript.

## Ethics declaration

The study was performed in accordance with the Declaration of Helsinki and approved by the Ethics Committee of Charité – Universitätsmedizin Berlin (approval #EA2/177/18). The parents gave their written consent for genetic testing and data publication.

## Conflict of interests

V.G. and D.L.W. are inventors on patent applications related to genome editing and therapeutics filed by Charité – Universitätsmedizin Berlin (V.G. and D.L.W.) and Baylor College of Medicine (D.L.W.); these applications are unrelated to the present study. The Wagner laboratory at Charité has received gene-editing reagents from Integrated DNA Technologies (IDT) and GenScript. D.L.W. is a paid consultant for CPTx GmbH and a co-founder of TCBalance Biopharmaceuticals GmbH, a company developing regulatory T cell therapies. None of these companies were involved in the design, conduct, analysis, or reporting of this study. All other authors have no competing interests to declare.

“During the preparation of this work the authors used DeepL in order to improve readability and language. After using this tool, the authors reviewed and edited the content as needed and take(s) full responsibility for the content of the publication.”

## Notes

### Competing Interest Statement

V.G. and D.L.W. are inventors on patent applications related to genome editing and therapeutics filed by Charité Universitaetsmedizin Berlin (V.G. and D.L.W.) and Baylor College of Medicine (D.L.W.); these applications are unrelated to the present study. The Wagner laboratory at Charité has received gene-editing reagents from Integrated DNA Technologies (IDT) and GenScript. D.L.W. is a paid consultant for CPTx GmbH and a co-founder of TCBalance Biopharmaceuticals GmbH, a company developing regulatory T cell therapies. None of these companies were involved in the design, conduct, analysis, or reporting of this study. All other authors have no competing interests to declare.

### Author Declarations

Ethics Commission of Charité - Universitaetsmedizin Berlin (approval #EA2/177/18) gave ethical approval for this work

