## Supplemental figures for "A combined genomics and lipidomics approach identifies SMS1-deficiency as a novel inherited metabolic disorder"

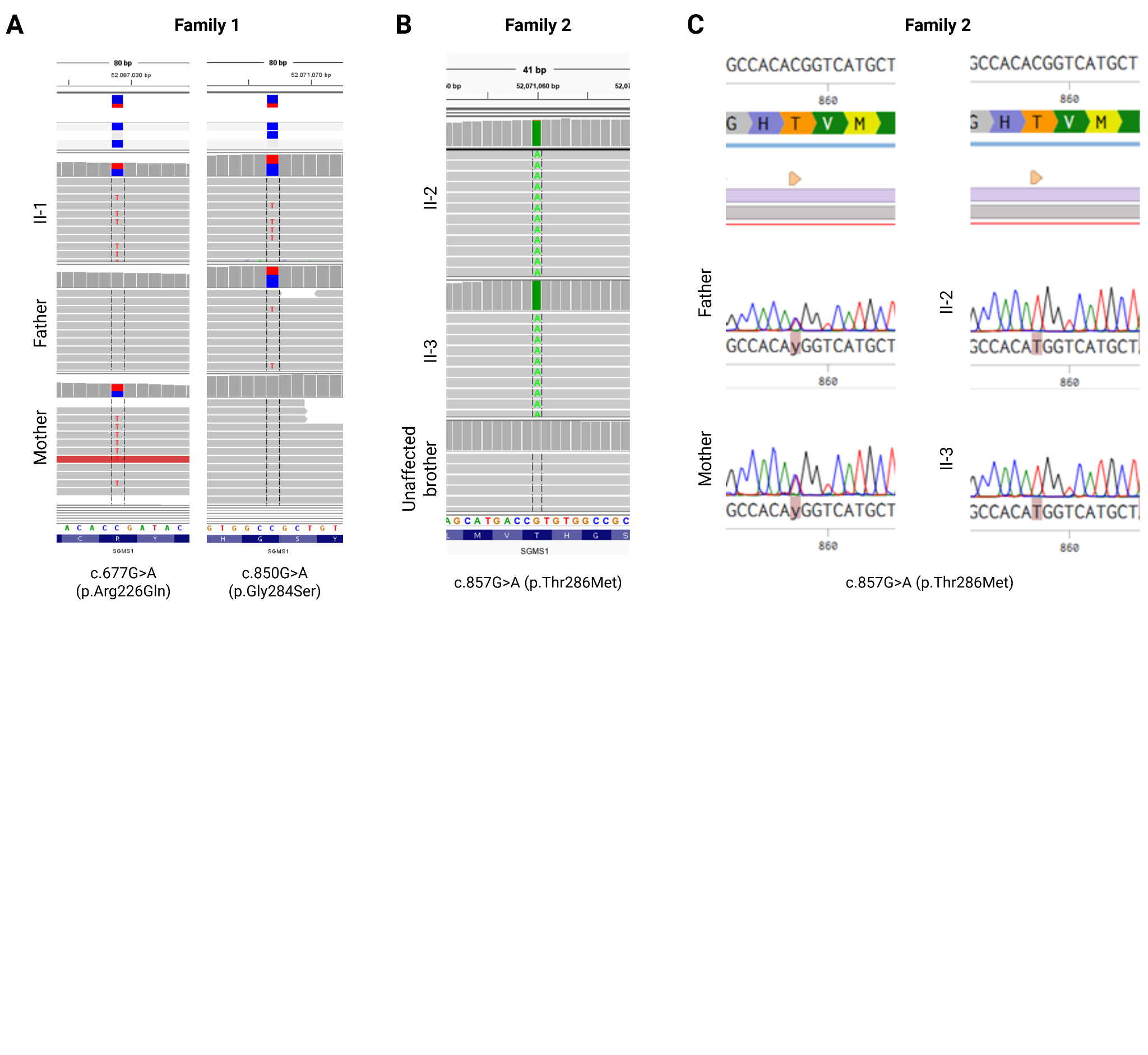

**Figure S1. Visualization of the detected missense variants.**

**A.** IGV Screenshots Family 1. **B.** IGV Screenshots Family 2. **C.** Sanger Traces Family 2.

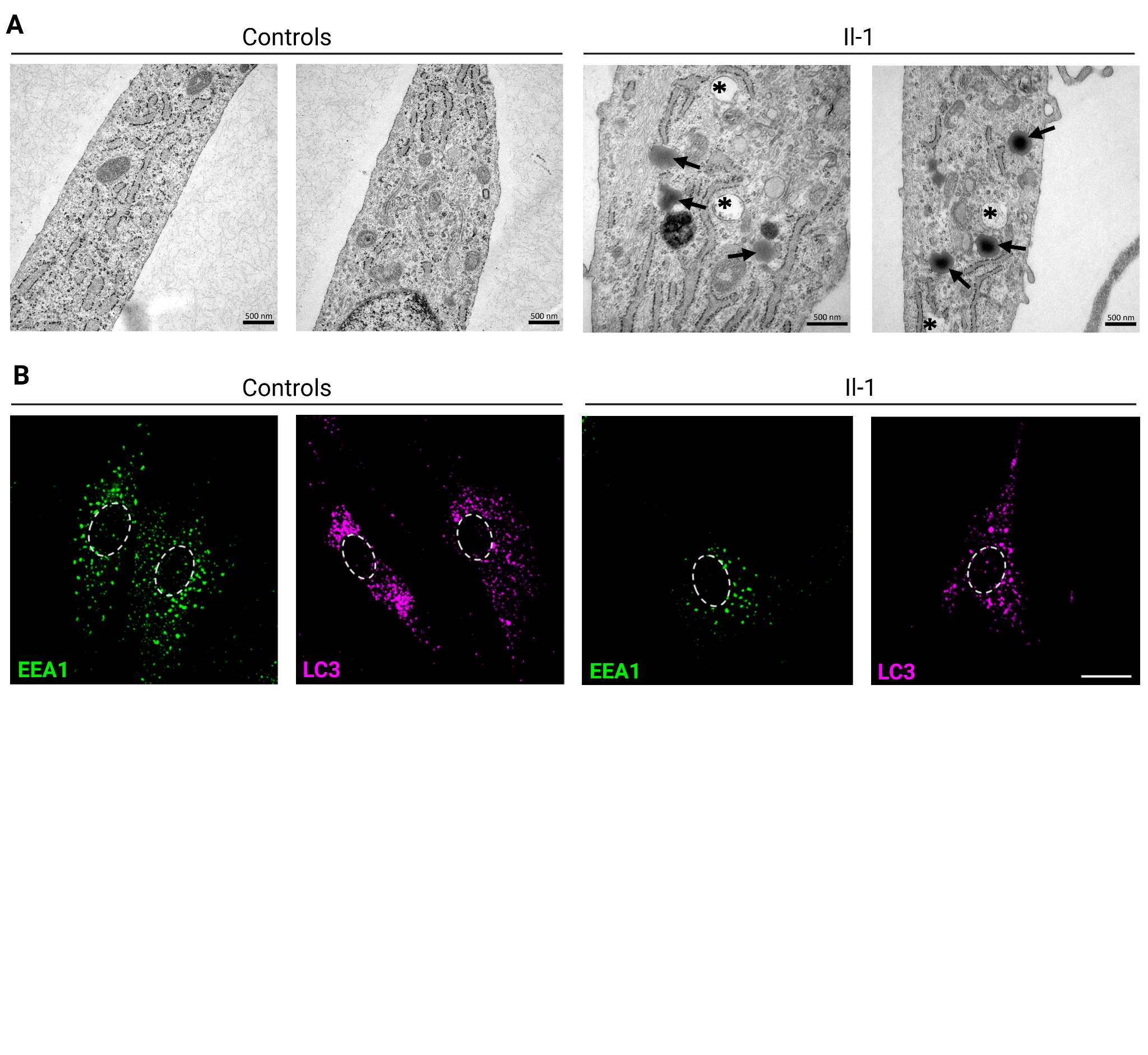

**Figure S2. Cellular imaging**

**A.** Electron microscopy images of fibroblasts. Arrows indicate lipid droplets and asterisks (*) indicate vacuoles observed in the fibroblasts of Il-1. The accumulation of lipid droplets and vacuoles is a hallmark feature of lipid storage disorders. Scale bar: 500 nm. **B.** Representative immunofluorescence staining of early endosomes marker EEA1 (green) and autophagy marker LC3 (purple) of patient-derived fibroblasts of individual 1 (II-1) and unaffected control (control). Nuclei are labeled with a dotted white line. Scale bar: 20 µm.

**Figure S3. Lentiviral overexpression of *SMGS1-WT***
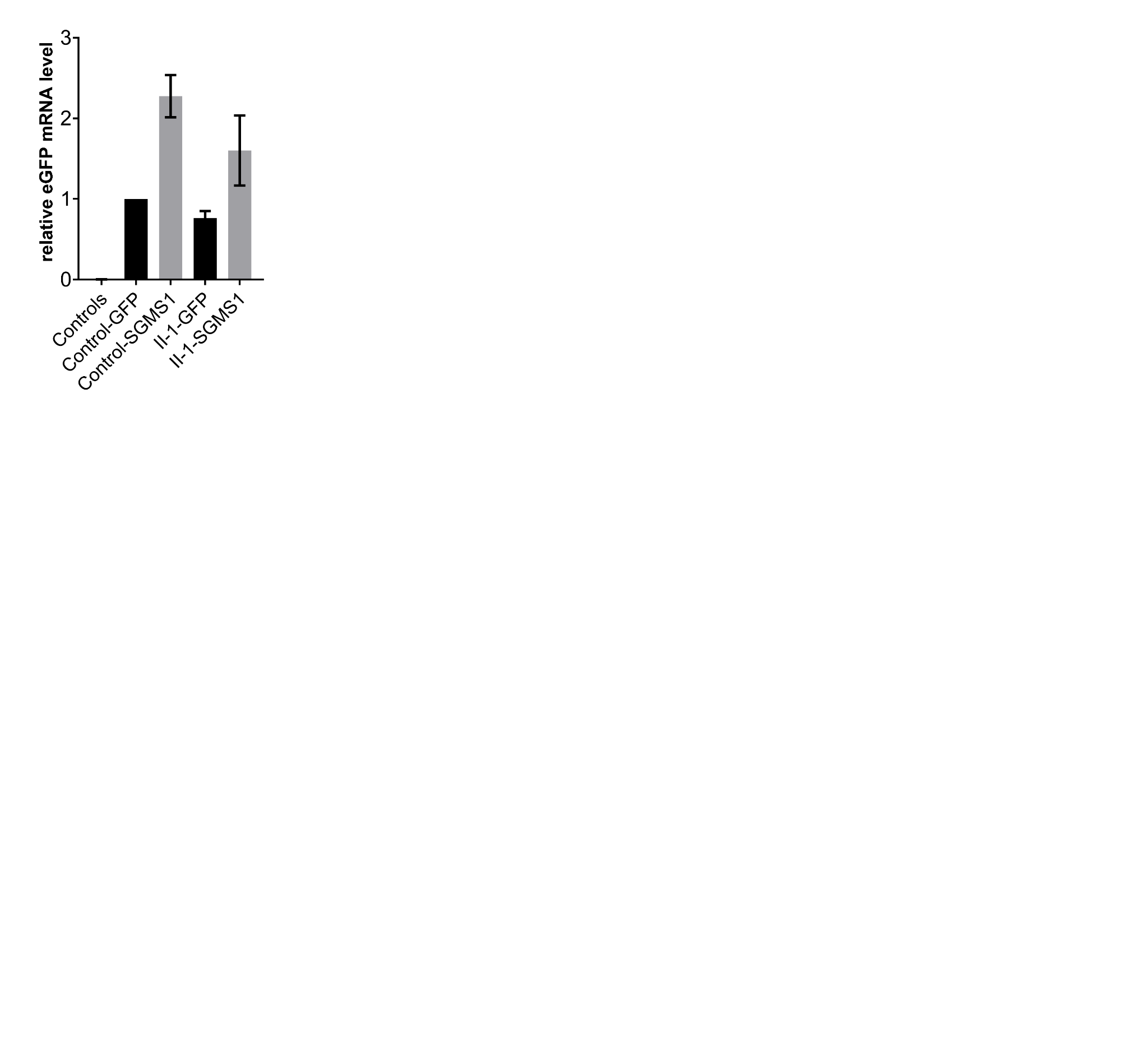

RT-PCR of GFP in cells post lentiviral gene transfer showing strong overexpression compared to untreated controls (n=3)**.**

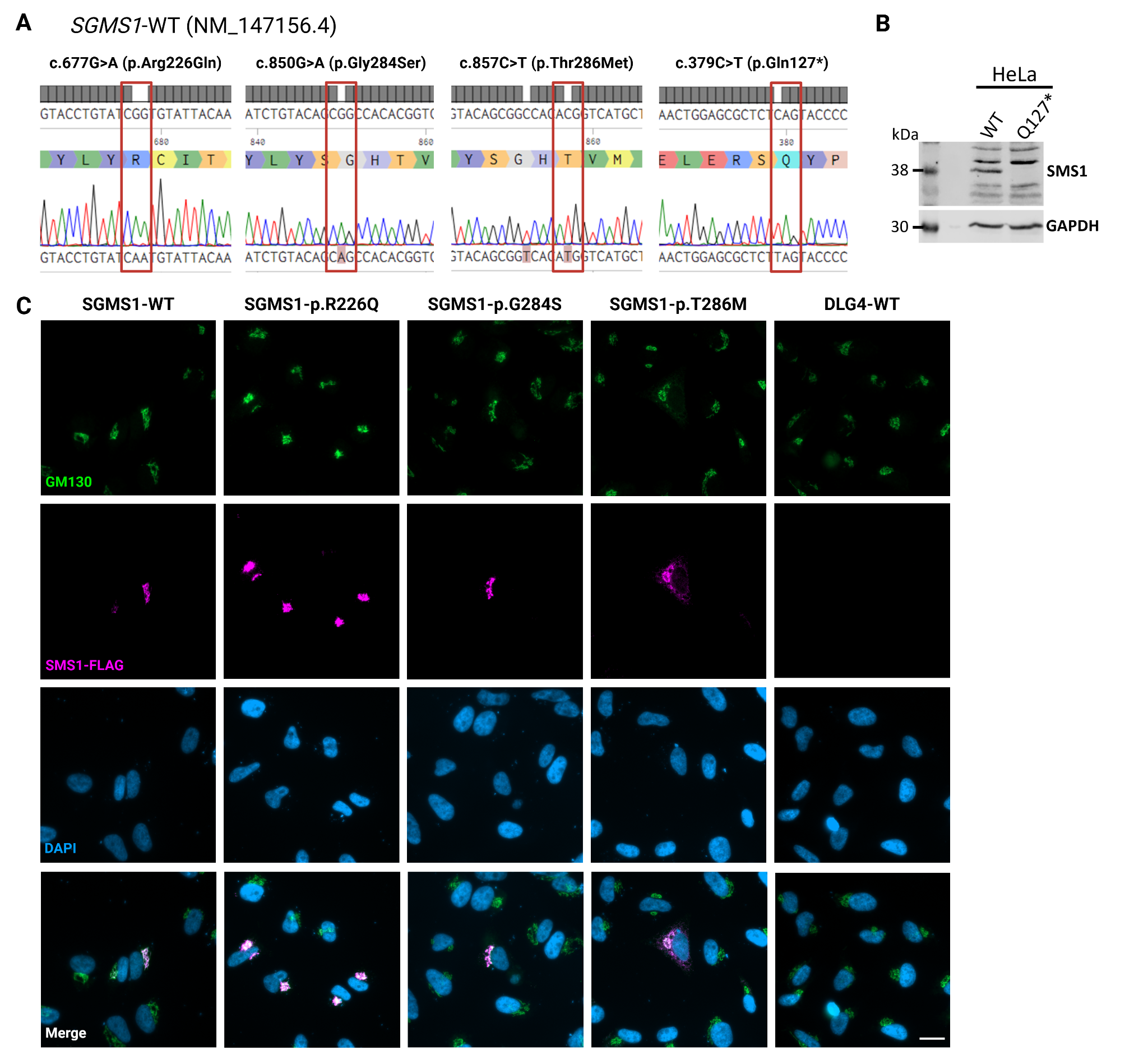

**Figure S4. Analysis of *SGMS1* variants in HeLa cell lines.**

**A.** Sanger Traces of homozygous HeLa cell lines. **B.** Immunoblot analysis in HeLa WT and SMS-KO (p.Q127*) cells confirmed the loss of SMS1 protein in the knockout cells. **C.** Representative immunofluorescence staining of SMS1-FLAG (pink) and *cis*-Golgi marker GM130 (green) of HeLa KO cells post transfection of plasmids expressing the SMS1 variants. DLG4-WT vector was used as a negative transfection control.

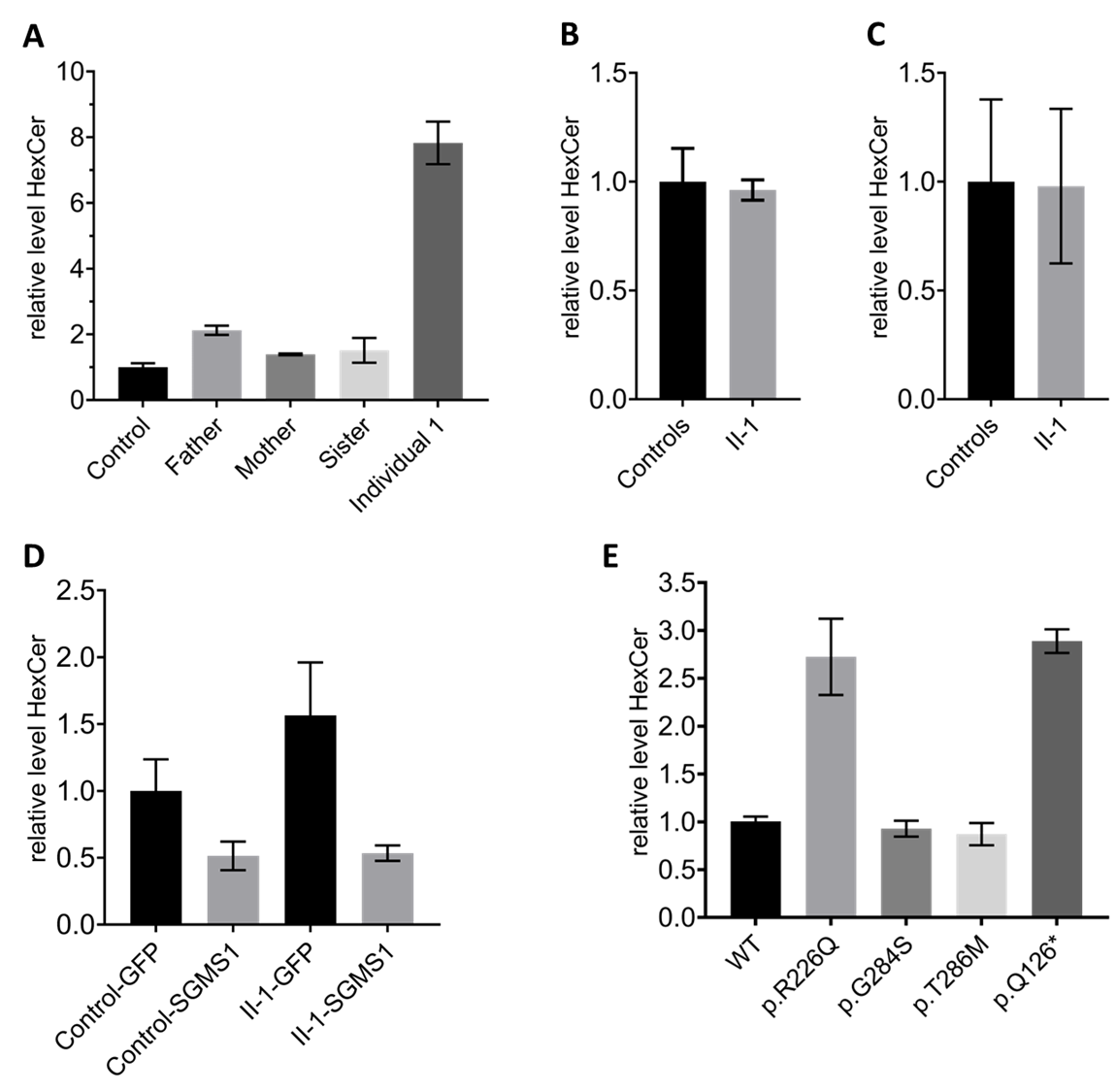

**Figure S5. HexCer-analysis in untargeted lipidomics:** HexCer levels from untargeted lipidomic analysis of **A.** EDTA-plasma, **B.** spinal fluid **C**. patient derived fibroblast **D.** patient derived fibroblasts post lentiviral overexpression, **E.** Genome edited HeLa cells. HexCer includes HexCer and Hex2Cer species.
