## Supplemental methods for "A combined genomics and lipidomics approach identifies SMS1-deficiency as a novel inherited metabolic disorder"

### **Lipid analysis of plasma, cerebrospinal fluid, and patient fibroblasts**

Quantitative mass spectrometric lipid analysis was performed on EDTA-blood plasma, cerebrospinal fluid (CSF), and fibroblast samples from patient 1 and control groups. Lipids were extracted in the presence of internal lipid standards. Plasma and CSF samples were extracted using the MMC method^1^ with few modifications using methanol/methyl tert-butyl ether (MTBE)/chloroform (MeOH/MTBE/CHCl₃; 1.33:1:1, v/v/v). A volume of 7.5 µL internal standard mix (PC, 69.8 pmol, 18:1-d7/15:0; SM, d18:1/18:1-d9, 34.9 pmol; Cer, 7 pmol, Cer d18:1/16:0-d9; LacCer, 7.0 pmol, d18:1-d7/24:1; GalCer, 7 pmol, d18:1-d7/13:0; SGalCer, 7 pmol, d18:1-d7/24:1, Avanti Research) was added to each Eppendorf Safe-Lock tube, followed by 20 µL of sample and 80 µL of HPLC-grade water. The contents were briefly vortexed, and 1 mL of MeOH/MTBE/CHCl₃ extraction solvent was added. Samples were vortexed thoroughly for 30 s, ultrasonicated on ice for 10 s, mixed for a further 10 s and were then incubated in an Eppendorf ThermoMixer at 4 °C and 950 rpm for 30 min. Protein was precipitated by centrifuging at 4 °C and 21,000 x *g* for 15 min. The organic phase was transferred to a new 1.5 ml Eppendorf safelock tube and dried under reduced pressure at 37 °C using a CentriVap concentrator. Fibroblast samples were extracted using an MTBE-based protocol with few modifications^2^. In addition, a pooled fibroblast sample was prepared as a quality control and extracted together with the other samples. Cell samples (5 µL of cellular pellets resuspended in MeOH:150 mM ammonium bicarbonate (1:1, v/v), corresponding to approx. 10E3 cells) were transferred into 2 mL microcentrifuge tubes, and the samples were spiked with 7.5 µL of the internal standard mix per sample. Samples were vortexed for 30 s, followed by the addition of 250 µL of ice-cold methanol. After vortexing for 20 s, 1 mL of MTBE was added, and the samples were vortexed for a further 20 s. The samples were then incubated for 1 h at 20 °C with constant agitation at 1,000 rpm in an Eppendorf ThermoMixer. Next, 300 µL of LC-MS-grade water was added, and the samples were vortexed for 20 s. The tubes were incubated in an ice bath for 10 min and centrifuged at 2,000 x *g* for 10 min at 4 °C. The upper organic phase (approximately 700 µL) was carefully transferred to 1.5 mL Eppendorf Safe-Lock tubes. The final organic phase was evaporated under reduced pressure at 37 °C using a CentriVap concentrator. Samples were either analyzed immediately or stored at -20 °C until analysis, which was typically performed within 1-2 days after extraction. Lipid extracts were reconstituted in 100 µL isopropanol and analyzed using an Orbitrap Exploris 240 mass spectrometer (Thermo Scientific) coupled to a Vanquish UHPLC system (Thermo Scientific). Electrospray ionization was performed using a H-ESI ion source. Mass spectrometry settings and scan procedures are listed in supplemental table S1. Samples were injected onto a BEH C18 UPLC column (2.1 mm internal diameter × 100 mm, 1.7 µm particle size) at a flow rate of 0.2 mL/min and a column temperature of 35 °C. The method duration was 20 min. Mobile phase A consisted of water/acetonitrile (60:40, v/v), and mobile phase B consisted of isopropanol/acetonitrile/water (88:10:2, v/v/v). Both mobile phases contained a final concentration of 10 mM ammonium acetate for negative-ion mode or 10 mM ammonium formate for positive-ion mode. The gradient was as follows: 40–100% B over 0–10 min; 100% B from 10–12 min; 100–40% B from 12–13 min; and 40% B from 13–20 min. Pooled quality control samples were analyzed at regular intervals throughout the LC analytical runs.

The ion-source parameters were as follows: H-ESI; spray voltage, +3.4 kV in positive-ion mode or -3.0 kV in negative-ion mode; sheath gas, 35; auxiliary gas, 7; transfer-tube temperature, 320 °C; and vaporizer temperature, 275 °C. MS1 spectra were acquired at a resolution of 120,000 over a scan range of *m/z* 200–1700. Data-dependent MS2 spectra were acquired using an isolation width of 1.5 *m/z*, a normalized collision energy (NCE) of 25–30%, an Orbitrap resolution of 30,000, a first mass of *m/z* 75, a maximum injection time of 54 ms, and an RF lens setting of 70%. Data acquisition and processing was performed using Thermo Scientific Xcalibur 4.7.102.25, Thermo Scientific Freestyle 1.8 SP QF1 and Skyline 26.1.0.057^3^. Lipid species were quantified by normalizing their peak areas to those of the corresponding class-specific internal standards of known amounts. All information is reported in the Lipidomics Minimal Reporting Checklist^4^ and MS data are available via Metabolights. Both data sets will be made publicly available upon publication.

### **Lipid analysis of HeLa cells**

Frozen HeLa cell pellets, as well as an extraction blank, were subjected to a lipid extraction with methyl-tert-butyl ether (MTBE)^2^. 400 µL of methanol were added to each pellet, along with 5 µL SPLASH™ LIPIDOMIX™ Mass Spec Standard containing 14 deuterated lipid standards. Samples were then sonicated in an ice-cooled ultrasonic bath for 30 min in 5-min on/off cycles. Subsequently, 900 µL of MTBE and 300 µL of H_2_O were added, followed by shaking for 10 min at 1000 rpm (Eppendorf Thermomix Comfort). After centrifugation for 10 min at 15,000 x g, the upper organic phase of each sample was transferred to a new vial. The remaining sample was re-extracted with 900 µL of MTBE/methanol/water (10:3:2.5, v/v/v), and the upper organic phase obtained during re-extraction was pooled with the corresponding phase from the previous extraction step. The pooled upper phases were evaporated via vacuum centrifugation. Dried samples were redissolved in chloroform/methanol (1:1, v/v) and stored at -80°C until measurement.

Immediately before measurement, the samples were dried under nitrogen and resuspended in 500 µL 2-propanol/chloroform/methanol (90:5:5, v/v/v). A solvent blank was prepared as well. Lipidomic analysis was performed using an Acquity UPLC BEH C8 column (1 mm x 100 mm, 1.7 µm; Waters Corporation) on a Dionex Ultimate 3000 XRS UHPLC-Orbitrap Velos Pro hybrid mass spectrometer (Thermo Fisher Scientific) equipped with a HESI II ion source. Data were collected in data-dependent acquisition mode. For full-scan profile spectra, the mass range was set to m/z 320-1,300 in positive mode and m/z 400-1,600 in negative mode. The mass resolution was 100,000 at m/z 400. For MS/MS, the ten most abundant ions in each cycle were subjected to fragmentation and centroided product spectra were collected. Additional LC-MS/MS parameters are listed in supplemental table S1.

The obtained raw data underwent lipid identification using Lipid Data Analyzer (LDA version 2.11.1)^5^ and peak integration using Skyline (Skyline-daily 26.1)^6^. Lipid assignments were further supported by the expected retention time order predicted by the equivalent carbon number^7^. Peak areas were normalized to the appropriate internal standards and log_2_-transformed. All information is reported in the Lipidomics Minimal Reporting Checklist ^4^.

### **Cell model generation**

For CRISPR-Cas9 gene editing, HeLa cells were transfected with precomplexed Cas9 ribonucleoproteins (RNP) and single-stranded Alt-R™ HDR Donor Oligo (IDT) (sgRNA/DNA sequences; supplemental table S2). The 100 bp DNA oligos served as HDR templates for the introduction of the G284S and T286M variant and consisted of homologous regions flanking the cleavage position. To prevent repeated cleavage after installing the variant, we included a silent variant of the PAM (GGT to AGT) on the T286M DNA template. The introduced G284S variant alters the targeted PAM sequence. RNPs consisting of 0.48 μL synthetic modified single guide RNA (sgRNA, 100 μM, IDT), 0.5 μL poly (L-) glutamic acid (100 μg/μL, Sigma-Aldrich) and 0.4 μL recombinant SpCas9 protein (61 μM, IDT) were mixed thoroughly and incubated for 15 min at RT. CBE sgRNAs for the installation of stop codons were designed using CRISPR-BETS ^8^.

To generate the R226Q and Q127* variants, the base editors CBE4max-SpG-P2A-EGFP (Addgene #139998)^9^ and BE4_RrA3F (Addgene #138340)^10^ were cloned into a plasmid containing a dT7 promoter, Kozak sequence, 5′ and 3′ UTRs (Trilink). First, linear DNA templates were generated by PCR (KAPA HiFi HotStart, Roche), incorporating a corrected T7 promoter and a 120 bp polyA tail (Primers in supplemental table S2). PCR products were verified by agarose gel electrophoresis and purified using the DNA Clean & Concentrator-5 kit (Zymo Research). In vitro transcription was performed as described in^11^ using the HiScribe™ T7 High Yield RNA Synthesis Kit (NEB) with N1-methyl-pseudouridine instead of uridine and co-transcriptional capping with CleanCap AG (Trilink). The IVT reaction was digested with DNase I (NEB) and mRNA was purified using the Monarch® RNA Cleanup Kit (NEB). RNA integrity and size were assessed by 1.5% agarose gel electrophoresis following denaturation (70 °C, 10 min) using RNA loading dye and an ssRNA ladder (NEB). mRNA was quantified by Nanodrop and stored at -80 °C. 2 μg of base editor mRNA and 0.48 μL of sgRNA were prepared before adding the cell suspension.

Detached HeLa cells were washed twice in PBS by centrifugation with 100 × g for 10 min at RT, resuspended in 20 μl P3 Electroporation Buffer (Lonza) at a density of 1 × 10^4^ cells/μL and mixed with 1 μg of HDR-template and 1.38 μL of RNP or the base editing components. Electroporation was performed using the 4D-Nucleofector (Lonza) with program CN-114. After the electroporation, 90 μL of pre-warmed cell culture medium was added to each well, followed by 10 min incubation at 37°C and 5% CO_2_. Afterwards, the cells were carefully resuspended and transferred to 6-well plates containing 2 mL pre-warmed medium. Following genomic DNA isolation (Qiagen, #69556), PCR amplification (Primers, supplemental table S2) and PCR clean up (Qiagen, #28106), gene editing efficiency was determined by sanger sequencing and ICE analysis^12^ for knock-in quantification after CRISPR-Cas9 editing and EditR^13^ for base editing quantification.
